# Generative Large Language Models for Automated Pathology Report Error Detection

**DOI:** 10.64898/2026.12.04.26369682

**Authors:** Andrew Liu, Jeremy Minkowitz, Miguel Carabaño, Yian Hu, Jun Jiang, Yanshan Wang

**Author notes:** Equal contribution (Jeremy Minkowitz, Miguel Carabaño).

## Abstract

Errors in pathology reports can compromise clinical documentation and patient care, yet automated detection of such errors remains underexplored. This study developed and evaluated a large language model (LLM)-based framework for detecting four types of pathology report errors: left/right, interval change, negation and transcription errors. We constructed a dataset of 1,322 pairs of error-free and corresponding error-containing pathology reports, comprising realistic reports derived from The Cancer Genome Atlas (TCGA) and synthetic reports generated using GPT-5.6 Luna. A surgical pathologist and a pathology fellow independently reviewed 198 synthetic error-containing reports, achieving strong inter-rater agreement (Cohen’s *κ* = 0.890); both reviewers agreed with the intended error labels for 88.9% of reports. We fine-tuned four LLMs, including Qwen-3.8-27B, Gemma-3-27B, Mistral-3.1-24B, and MedGemma-27B, and evaluated against a fine-tuned BiomedBERT baseline under zero-shot prompting. In the zero-shot evaluation, Mistral-3.1-24B achieved the highest macro F1 score (0.920), followed by Qwen-3.8-27B (0.911), MedGemma-27B (0.889), Gemma-3-27B (0.867), and BiomedBERT (0.788). Paired bootstrap analyses demonstrated significant improvements over BiomedBERT in detecting interval change and negation errors for all LLMs, with significant improvements in left/right error detection for three models. Few-shot prompting did not consistently improve performance, highlighting the importance of evaluating prompting strategies empirically. These findings demonstrate the potential of fine-tuned LLMs to support automated pathology report error detection.

## I. Introduction

Pathologists examine specimens tissue samples microscopically according to strict guidelines to ensure accurate and consistent interpretation.^1^ Their observation findings are documented in pathology reports. Although an experienced pathologist may reach a diagnosis within seconds, documenting the findings through typing or dictation can require considerably more time.^2^ To streamline this process, automatic speech recognition systems (ASR) are increasingly used to convert pathologists’ spoken observations into written text during report generation.^3,4^

Despite significant advancements in ASR technologies, these systems may still produce inaccurate text, potentially introducing errors into clinical documentation,^5,6,7^ particularly when processing complex medical language,^8^ specialized pathology terminology,^9^ or in the presence of environmental background noise.^10^ These challenges can compromise the quality and reliability of electronic health records.^11,12^ In pathology, such errors may undermine the accuracy of clinical documentation in some cases, while contributing to diagnostic delays or even serious clinical consequences in others.^13^

Pathology reports must accurately capture and communicate clinically relevant findings, making reliable report generation an important component of diagnostic practice. Efforts to improve reporting accuracy have traditionally included the development of standardized formats and structured reporting systems.^14,15,16^ Nevertheless, ensuring accuracy and consistency in pathology reports remains challenging,^17^ particularly when documenting complex diagnostic findings and communicating clinically meaningful information in natural language.^18^

The emergence of large language models (LLMs) has introduced new opportunities for improving ASR performance in specialized clinical settings. By leveraging broad linguistic knowledge and contextual relationships learned from large-scale datasets, LLMs can potentially identify transcription inaccuracies that conventional ASR systems may fail to recognize.^19,20^ Although LLM-based methods have achieved considerable progress across a range of medical natural language processing tasks, including oncology,^21,22^ radiology,^23,24^ and clinical and electronic health record (EHR) documents,^25,26,27,28^ their application to identify and classify errors in pathology reports remains relatively underexplored, particularly for supporting quality assurance in report generation.

Recent studies have explored automated error detection in pathology reports using computational algorithms and LLMs. For example, Ye and Tan^29^ developed computational algorithms to detect surgical pathology report defects, including transcription errors and tissue-block designation errors, demonstrating the potential of automated methods to improve report quality. However, these rule-based methods rely on predefined error patterns, potentially limiting their ability to detect novel errors or those requiring contextual and semantic understanding. Yang et al.^30^ investigated the use of GPT-4 for automated error detection in pathology reports and compared its performance with that of pathologists, demonstrating the potential of generative large language models to support pathology report quality assurance. The study focused on a single generative large language model and did not evaluate the relative performance of different LLM architectures, limiting the generalizability of the findings. Furthermore, this study did not investigate the effects of different prompting strategies on error detection performance, leaving it unclear how the inclusion of in-context examples influences model effectiveness. These gaps highlight the need for systematic evaluations of different fine-tuned generative LLMs and prompting strategies to better understand their effectiveness in detecting diverse categories of pathology report errors.

## II. Materials and Methods

We developed and evaluated an LLM-based framework for detecting and classifying errors in pathology reports, with the objective of assessing its ability to identify clinically relevant discrepancies and distinguish among predefined error categories. In this study, we considered four types of errors that may arise during pathology report generation: left/right errors, interval change errors, negation errors, and transcription errors.

Left/right errors occur when the anatomical laterality of a reported finding is incorrectly transcribed. For example, a finding originally documented in the left breast may be incorrectly attributed to the right breast, potentially affecting the interpretation and clinical management of the case. Interval change errors involve incorrect representation of changes in findings between different examinations or time points. Examples include inaccurate descriptions of changes in lesion size, disease extent, or other clinically relevant characteristics. Such discrepancies may result in an incorrect assessment of disease progression, regression, or stability. Negation errors occur when the presence or absence of a finding is incorrectly represented during transcription. Such errors may result from introducing an unintended negative statement, omitting an existing negation, or otherwise changing the polarity of a statement. For instance, a statement indicating that there is no evidence of malignancy could be transcribed in a manner that incorrectly indicates the presence of malignancy. Transcription errors encompass inaccuracies that arise when spoken pathology observations are converted into written text and do not fall into the other predefined categories. These errors may include misspellings, typographical mistakes, inappropriate word substitutions, or incorrect medical terminology that can alter or obscure the intended meaning of the report.

### A. Dataset Construction and Data Preprocessing

The dataset consists of two parts (shown in TABLE I). The first component of the dataset was obtained from The Cancer Genome Atlas (TCGA) pathology report collection. The original pathology reports were provided in PDF format. To enable automated processing and subsequent analysis, we applied a PDF-to-TXT conversion pipeline described in Kefeli and Tatonetti’s work,^31^ which used optical character recognition (OCR) together with customized post-processing to extract the textual content of pathology reports. This process generated a machine-readable corpus of 9,523 pathology reports in plain-text (TXT) format. The reports contained a mean of 560 words per report (SD = 484). The resulting reports were then processed using a predefined section ontology designed to identify and standardize the major components of a pathology report. The ontology, illustrated in Fig.1, included eight categories: Clinical Information, Specimen Information, Gross Description, Microscopic Description, Diagnosis, Synoptic Report, Comment, and Section Summary. Because the same type of information may be labeled using different section headers across reports, each canonical section was associated with a set of predefined header aliases. Section headers were normalized and matched against these canonical names to identify the corresponding section.

**Fig 1:**
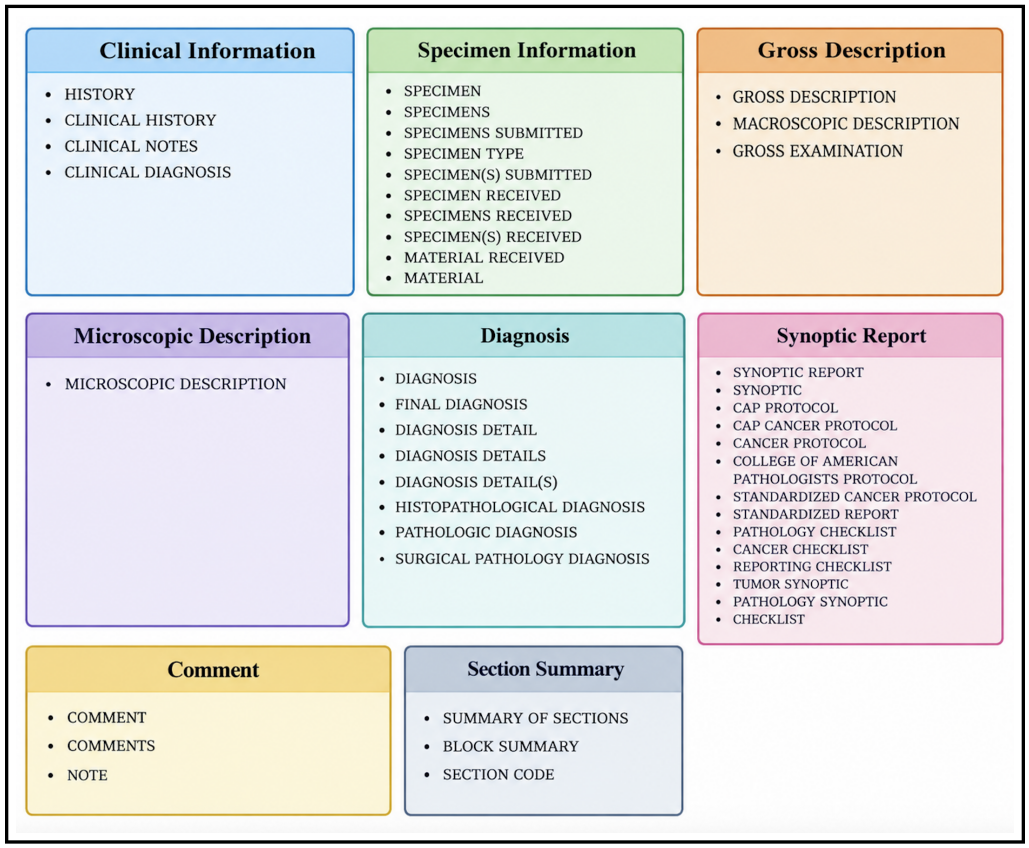
Ontology of Pathology Report Sections.

**TABLE I:**
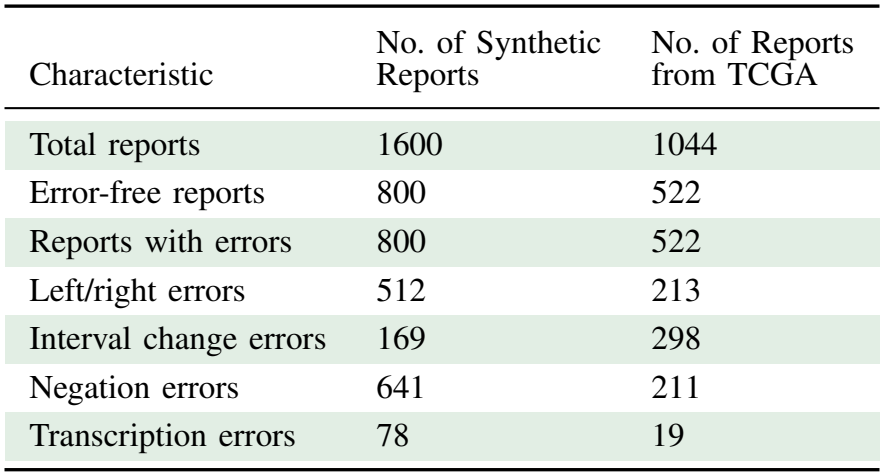
Statistics of the Dataset.

| Characteristic | No. of Synthetic Reports | No. of Reports from TCGA |
|---|---|---|
| Total reports | 1600 | 1044 |
| Error-free reports | 800 | 522 |
| Reports with errors | 800 | 522 |
| Left/right errors | 512 | 213 |
| Interval change errors | 169 | 298 |
| Negation errors | 641 | 211 |
| Transcription errors | 78 | 19 |

Based on the identified headers, the content of each report was organized into the corresponding standardized sections. When the same section appeared multiple times within a report, the corresponding content was combined into a single section. Reports in this study were required to include at least the three key sections: Gross Description, Microscopic Description, and Diagnosis, as these sections contain the core pathological findings and diagnostic information. In addition, each required section had to contain non-empty text to ensure that sufficient information was available for subsequent analysis. Reports that did not meet these inclusion criteria were excluded, resulting in 549 pathology reports. We then applied an additional length-based filtering criterion and excluded 27 reports whose word counts exceeded the upper threshold of 1,528 words (mean + 2 SD). After this filtering step, 522 pathology reports remained for subsequent analysis. These reports were derived from 27 TCGA programs, with their distribution across the programs summarized in Fig. 2.

**Fig 2:**
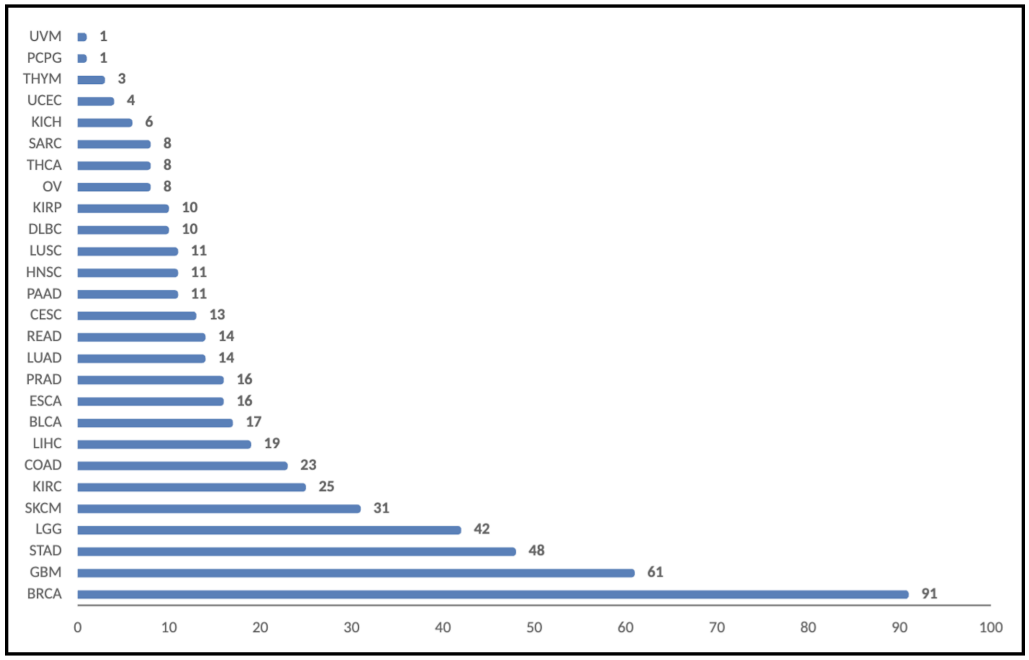
Distribution of the 522 pathology reports across TCGA programs.

For each of these error-free reports, a corresponding report containing errors was generated using GPT-5.6 Luna (gpt-5.6-luna) with carefully crafted prompts that provided detailed instructions for intentionally introducing one or more clinically plausible, predefined errors into the reports. This prompt-based approach was adapted from a previously described methodology for generating error-containing radiology reports.^23^ Fig. 3 shows the prompts used for GPT-5.6 Luna to generate synthetic pathology reports. Given these prompts as input, the model followed the specified instructions to produce the corresponding synthetic pathology reports.

**Fig 3:**
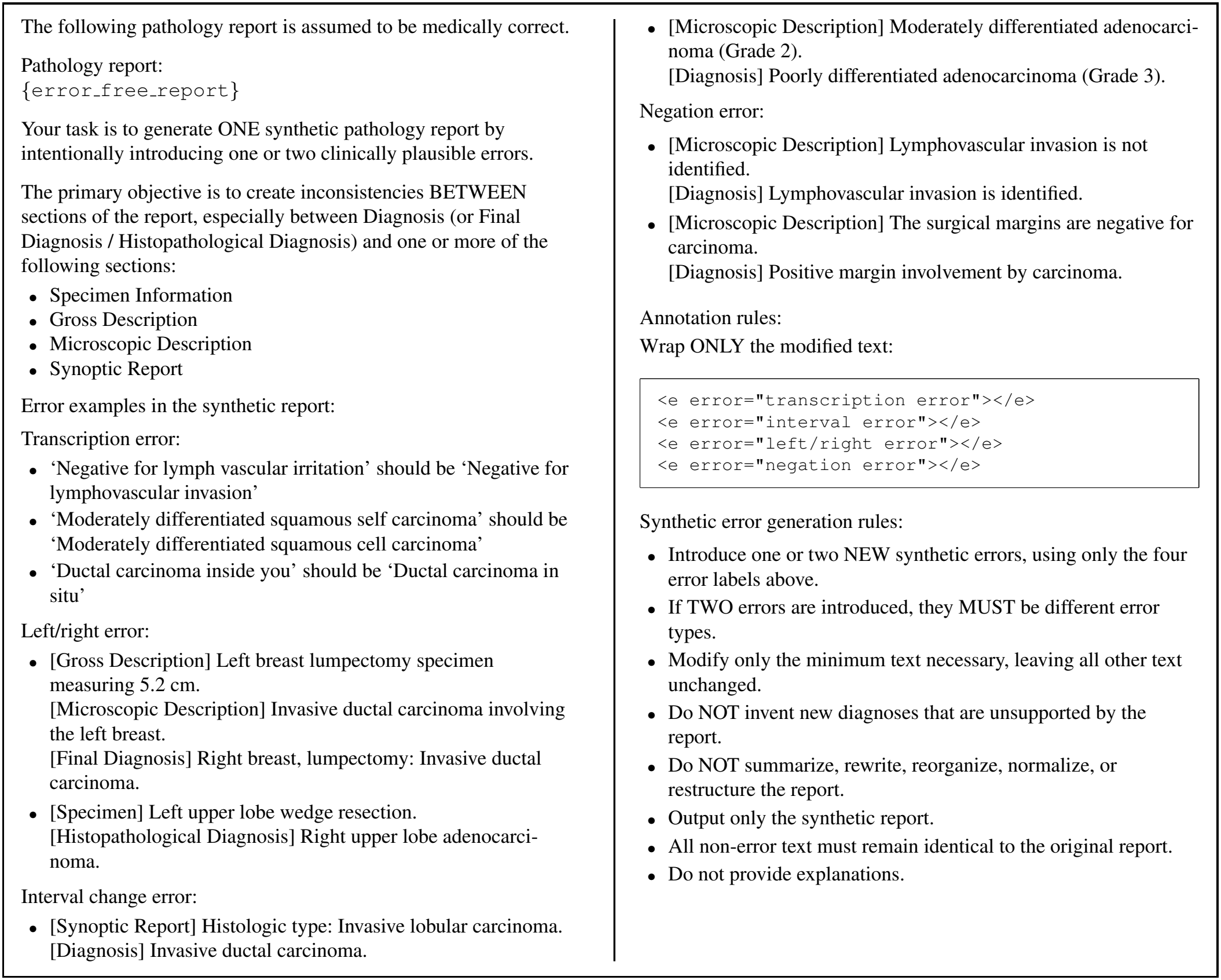
Prompts for GPT-5.6 Luna used to generate synthetic pathology reports from the TCGA database.

The second part of the dataset consisted of fully synthetic error-free and error-containing pathology reports generated by GPT-5.6 Luna using predefined prompts, as illustrated in Fig. 4. This synthetic dataset was developed to ensure balanced representation across diverse cancer types and expand the dataset with additional examples of predefined errors. Specifically, an equal number of report pairs was generated for each of the 32 cancer programs represented in TCGA, reducing potential imbalances in cancer type representation while increasing the diversity and volume of training examples. The prompts provided explicit instructions to guide the LLM in generating clinically relevant and realistic pathology reports that reflected the structure, terminology, and content of routine pathology documentation. For each TCGA cancer program, 25 pairs of error-free and corresponding error-containing reports were generated, resulting in a total of 800 report pairs.

**Fig 4:**
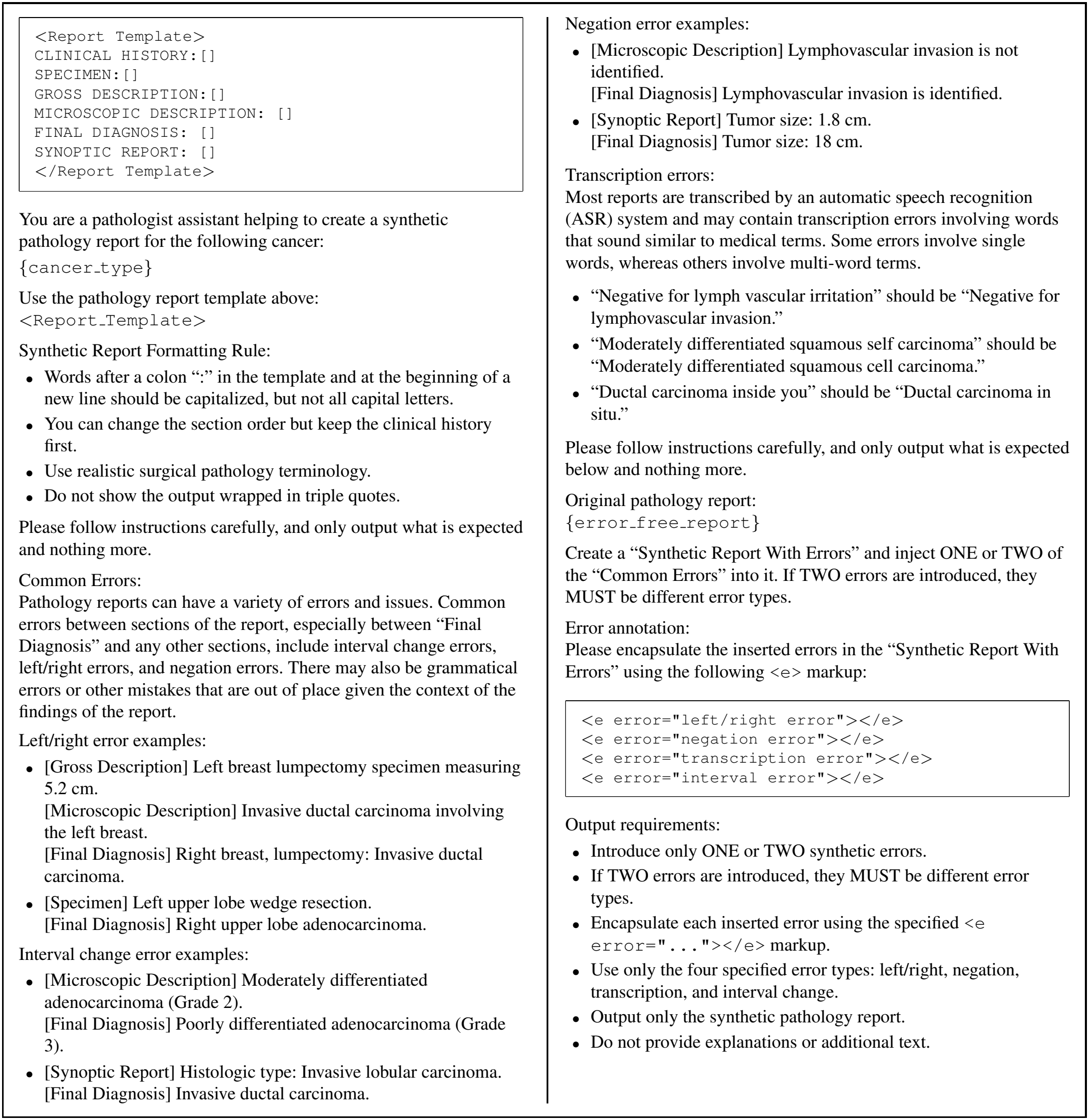
Prompts used with GPT-5.6 Luna for the generation of 800 error-free synthetic pathology reports and 800 synthetic pathology reports containing clinically plausible errors.

A total of 1,322 pairs of pathology reports were included in the experiment. For experimental evaluation, the dataset was divided into training and test sets at a ratio of 4:1, comprising 1,057 pairs in the training set and 265 pairs in the test set. To prevent data leakage, each error-free report and its corresponding error-containing report were kept within the same subset.

### B. Model Development and Configurations

Four widely accessible open-source LLMs, including Qwen-3.8-27B, Gemma-3-27B, Mistral-3.1-24B, and MedGemma-27B, were fine-tuned using Quantized Low-Rank Adapters(QLoRA).^32^ Each model was fine-tuned on the training set, while the test set was reserved for evaluation. BiomedBERT, a domain-specific biomedical encoder model well suited for text classification, was also fine-tuned on the same training set and served as the baseline.

For the QLoRA models, 4-bit NF4 quantization with bfloat16 computation was used, with LoRA adapters applied to the attention and feed-forward projection layers. Models were trained for 3 epochs with a batch size of 2, a learning rate of 2 *×* 10^*−*4^, cosine learning-rate scheduling, and 10 warm-up steps. AdamW optimizer were used, with a maximum sequence length of 1,024 tokens. BiomedBERT was fine-tuned using a learning rate of 3 *×* 10^*−*5^, a batch size of 4, and a maximum sequence length of 512 tokens. The original training set was divided into training and validation subsets using a 9:1 split. The final model checkpoint was selected based on the highest macro-F1 score on the validation set, while the held-out test set was reserved for final evaluation. During inference, Qwen-3.8-27B, Gemma-3-27B, Mistral-3.1-24B, MedGemma-27B, and BiomedBERT were all inferred using a batch size of one.

### C. Model Evaluation and Comparision

Model performance was evaluated using precision, recall, and F1 score for pathology report error detection. Overall performance was measured using the macro-averaged F1 score across the four predefined error types. Uncertainty was assessed using a nonparametric bootstrap procedure, in which 100 bootstrap samples were generated by resampling 530 reports from the test set with replacement. The macro-averaged F1 score was calculated for each bootstrap sample, and the resulting distribution was used to estimate the 95% confidence interval (CI).

Since all models were evaluated on the same test examples, we used paired bootstrap tests to compare model performance while accounting for the paired evaluation design. Comparisons were conducted separately for each of the four error categories. For each pairwise comparison, the difference in F1 scores between the two models was calculated using the same bootstrap samples, and the resulting distribution was used to estimate the 95% confidence interval (CI) for the F1 score difference. Two-sided *p*-values were calculated to assess statistical significance, and the Holm–Bonferroni method was applied to adjust for multiple pairwise comparisons. An adjusted *p*-value *<* 0.05 was considered statistically significant.

### D. Prompt Designs

Models were evaluated under three in-context learning settings: zero-shot, one-shot, and four-shot prompting. The zero-shot prompt contained no demonstration examples and relied solely on the task instructions. The one-shot strategy included a single example randomly selected from the training set to demonstrate the expected input-output format. The four-shot strategy extended this approach by providing four examples randomly selected from the training set, with one example representing each of the four predefined error categories. These demonstration examples corresponded to Example_Label and Example_text in Fig. 5B for one-shot prompting and Example_LR, Example_Int, Example_Neg, and Example_Tran in Fig. 5C for four-shot prompting.

**Fig 5:**
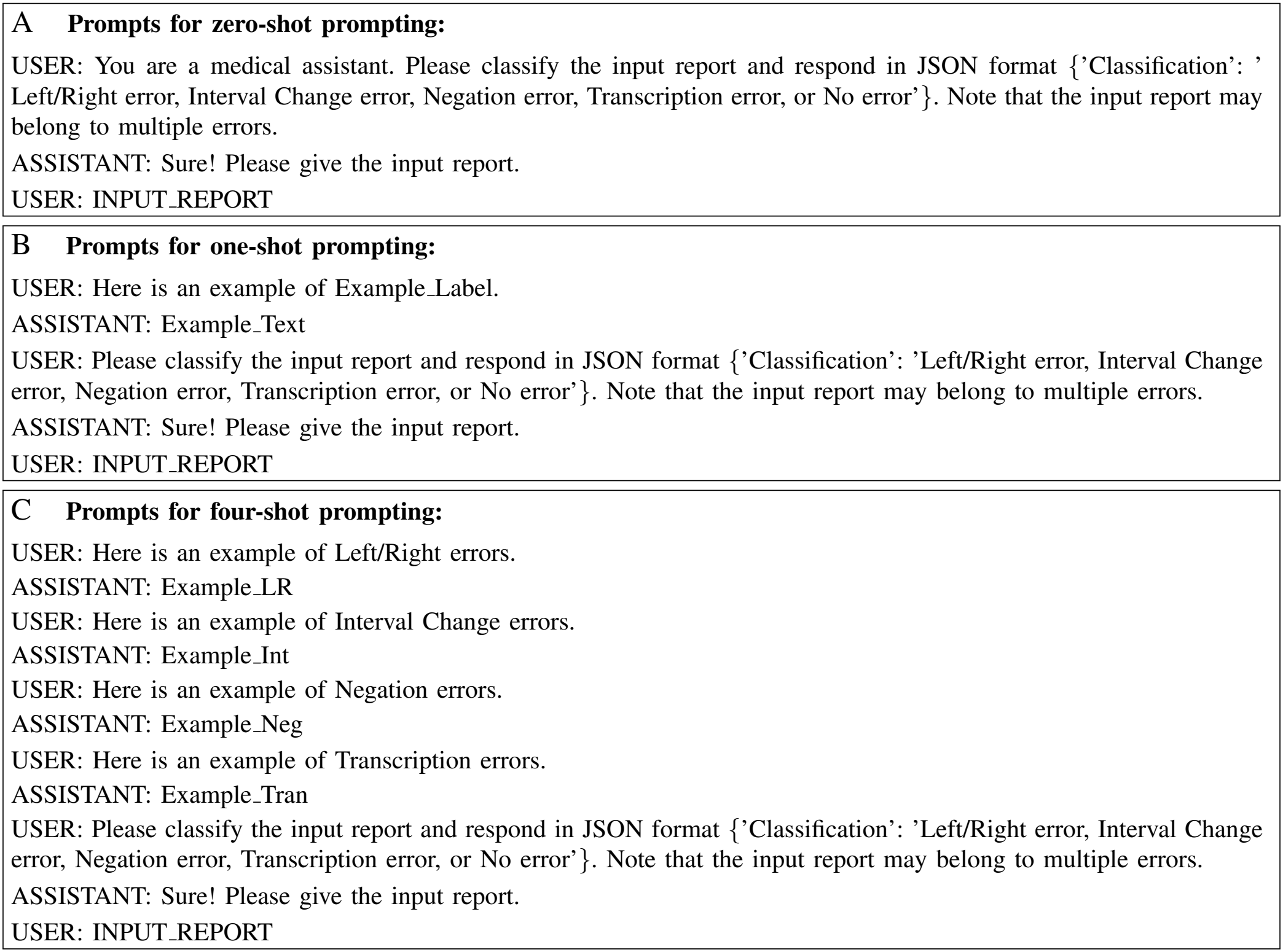
Example prompt designs. (A) zero-shot prompt. (B) one-shot prompt. (C) four-shot prompt. INPUT_REPORT refers to an input report from the test set. Example_Text is an example report from the training set, Example_Label is the label of the example report, Example_LR is an example report containing a left/right error from the training set, Example_Int is an example report containing an interval change error, Example_Neg is an example report containing a negation error, and Example_Tran is an example report containing a transcription error.

## III. Results

### A. Technical Validation of Synthetic Data

To evaluate the quality of the synthetic reports, 198 reports were selected from the dataset, with each containing a single, specific error. These synthetic reports were generated with GPT-5.6 Luna following the method outlined in Fig 2 and Fig 3. Each synthetic report was independently reviewed by a surgical pathologist and a pathology fellow to determine whether the generated error type was accurate. Inter-annotator agreement between the two experts was assessed using Cohen’s *κ* coefficient, yielding a value of 0.890, indicating almost perfect agreement between the two reviewers. To further assess the validity of the synthetic error labels, each reviewer’s judgment was compared with the intended error type assigned during report generation. The resulting Cohen’s *κ* coefficients were 0.933 and 0.889 for the two reviewers, respectively, indicating almost perfect agreement between the expert assessments and the intended error labels. These findings provide additional evidence that the synthetic reports generally reflected their intended error categories accurately.

In addition, the accuracy of the assigned error types in the synthetic reports was evaluated based on whether both experts agreed with the error type intended by GPT-5.6 Luna. Overall, both reviewers agreed with the intended error types in 176 of the 198 reports (88.9%). The agreement rates were 88.9% (48/54) for interval change errors, 94.1% (64/68) for left/right errors, 85.9% (61/71) for negation errors, and 60.0% (3/5) for transcription errors These results indicate that the synthetic reports generally represented their intended error types accurately, although the accuracy varied across error categories.

### B. Performance of LLMs in Error Detection

TABLE II summarizes the performance of the five modles across four pathology report error categories. All four fine-tuned generative language models achieved higher macro F1 scores than the BiomedBERT baseline (0.788). Mistral-3.1-24B achieved the highest macro F1 score (0.920), followed by Qwen-3.8-27B (0.911), MedGemma-27B (0.889), and Gemma-3-27B (0.867). Performance varied across error categories. Left/right errors were detected most accurately, with F1 scores ranging from 0.926 to 0.977 across all models. For interval change errors, F1 scores ranged from 0.747 to 0.891, with Mistral-3.1-24B achieving the highest score (0.891), closely followed by Qwen-3.8-27B (0.889). Negation detection was consistently strong among the generative models, yielding F1 scores between 0.937 and 0.952, compared with 0.750 for BiomedBERT. Transcription errors exhibited greater variation in performance, with F1 scores ranging from 0.667 to 0.895 among the generative models. Overall, these results suggest that fine-tuned generative language Overall, these results suggest that fine-tuned generative language models achieved better observed performance than BiomedBERT, although the magnitude of improvement varied across error categories. The overlap in 95% confidence intervals for some model comparisons further highlights the need for statistical significance testing to determine whether the observed performance differences are statistically significant within each error category.

**TABLE II:** Model performance by error type (zero-shot inference)

| Model | Error Type | Precision | Recall | F1 | 95% CI |
|---|---|---|---|---|---|
| Qwen-3.8-27B |  |  |  |  |  |
|  | Left/right | 0.977 | 0.977 | 0.977 | [0.957, 0.993] |
|  | Interval change | 0.848 | 0.933 | 0.889 | [0.845, 0.932] |
|  | Negation | 0.949 | 0.944 | 0.947 | [0.922, 0.968] |
|  | Transcription | 0.850 | 0.810 | 0.829 | [0.693, 0.939] |
|  | Macro F1 score | ... | ... | 0.911 | ... |
| Gemma-3-27B |  |  |  |  |  |
|  | Left/right | 0.984 | 0.962 | 0.973 | [0.942, 0.988] |
|  | Interval change | 0.845 | 0.911 | 0.877 | [0.831, 0.922] |
|  | Negation | 0.966 | 0.939 | 0.952 | [0.927, 0.970] |
|  | Transcription | 0.800 | 0.571 | 0.667 | [0.479, 0.854] |
|  | Macro F1 score | ... | ... | 0.867 | ... |
| Mistral-3.1-24B |  |  |  |  |  |
|  | Left/right | 0.941 | 0.970 | 0.955 | [0.925, 0.978] |
|  | Interval change | 0.872 | 0.911 | 0.891 | [0.845, 0.934] |
|  | Negation | 0.919 | 0.955 | 0.937 | [0.908, 0.960] |
|  | Transcription | 1.000 | 0.810 | 0.895 | [0.805, 0.976] |
|  | Macro F1 score | ... | ... | 0.920 | ... |
| MedGemma-27B |  |  |  |  |  |
|  | Left/right | 0.984 | 0.962 | 0.973 | [0.948, 0.988] |
|  | Interval change | 0.875 | 0.856 | 0.865 | [0.822, 0.917] |
|  | Negation | 0.949 | 0.927 | 0.938 | [0.906, 0.963] |
|  | Transcription | 0.800 | 0.762 | 0.780 | [0.648, 0.911] |
|  | Macro F1 score | ... | ... | 0.889 | ... |
| BiomedBERT |  |  |  |  |  |
|  | Left/right | 0.952 | 0.902 | 0.926 | [0.897, 0.951] |
|  | Interval change | 0.774 | 0.722 | 0.747 | [0.679, 0.804] |
|  | Negation | 0.763 | 0.737 | 0.750 | [0.695, 0.798] |
|  | Transcription | 1.000 | 0.571 | 0.727 | [0.542, 0.905] |
|  | Macro F1 score | ... | ... | 0.788 | ... |

Paired bootstrap comparisons were conducted to evaluate the performance of each fine-tuned generative language model against BiomedBERT across four pathology report error categories. P-values were adjusted using the Holm–Bonferroni procedure to account for multiple comparisons. Table III illustrates the results of the paired bootstrap comparisons. All four generative models significantly outperformed BiomedBERT in interval change and negation error detection. For left/right errors,Qwen-3.8-27B, Gemma-3-27B, and MedGemma-27B showed statistically significant improvements, whereas the difference for Mistral-3.1-24B was not significant. None of the reported comparisons for transcription errors remained statistically significant after multiple-comparison correction.

**TABLE III:** Paired bootstrap comparisons of F1 scores between generative language models and BiomedBERT. Confidence intervals (CIs) represent 95% bootstrap intervals for the F1 differences. *p*-values were adjusted using the Holm–Bonferroni method across 16 comparisons. Statistical significance was defined as an adjusted *p*-value *<* 0.05 ^*∗*^ means significant

| Error Type | Model | ΔF1 | 95% CI | *p*-value | Adjusted *p* |
|---|---|---|---|---|---|
| Left/right | Qwen-3.8-27B | 0.051 | [0.024, 0.082] | 0.002 | 0.015<sup>*</sup> |
|  | Gemma-3-27B | 0.047 | [0.020, 0.078] | 0.002 | 0.015<sup>*</sup> |
|  | Mistral-3.1-24B | 0.029 | [0.001, 0.060] | 0.053 | 0.210 |
|  | MedGemma-27B | 0.047 | [0.023, 0.076] | 0.002 | 0.015<sup>*</sup> |
| Interval change | Qwen-3.8-27B | 0.142 | [0.071, 0.217] | 0.001 | 0.009<sup>*</sup> |
|  | Gemma-3-27B | 0.130 | [0.059, 0.206] | 0.001 | 0.010<sup>*</sup> |
|  | Mistral-3.1-24B | 0.144 | [0.073, 0.218] | < 0.001 | 0.002<sup>*</sup> |
|  | MedGemma-27B | 0.118 | [0.045, 0.198] | 0.004 | 0.023<sup>*</sup> |
| Negation | Qwen-3.8-27B | 0.197 | [0.145, 0.251] | < 0.001 | 0.002<sup>*</sup> |
|  | Gemma-3-27B | 0.202 | [0.151, 0.256] | < 0.001 | 0.002<sup>*</sup> |
|  | Mistral-3.1-24B | 0.187 | [0.136, 0.241] | < 0.001 | 0.002<sup>*</sup> |
|  | MedGemma-27B | 0.188 | [0.137, 0.241] | < 0.001 | 0.002<sup>*</sup> |
| Transcription | Wen3.8 | 0.102 | [-0.056, 0.284] | 0.233 | 0.700 |
|  | Gemma-3-27B | -0.061 | [-0.194, 0.067] | 0.356 | 0.711 |
|  | Mistral-3.1-24B | 0.167 | [0.039, 0.339] | 0.034 | 0.171 |
|  | MedGemma-27B | 0.053 | [-0.097, 0.229] | 0.506 | 0.711 |

### C. Impact of Different Prompting Strategies on Model Performance

Table IV and Table VI illustrate the F1 scores of the fine-tuned generative large language models under one-shot and four-shot prompting strategies. Under one-shot prompting, Qwen-3.8-27B achieved the highest macro F1 score (0.878), followed by Gemma-3-27B (0.848), MedGemma-27B (0.822), and Mistral-3.1-24B (0.778). For left/right error detection, Qwen-3.8-27B achieved the highest F1 score (0.969), while Gemma-3-27B performed best for interval change errors (0.863). Qwen-3.8-27B also achieved the highest F1 score for negation (0.931) and transcription errors (0.766). Negation detection was generally strong across all four models, with F1 scores ranging from 0.899 to 0.931. In contrast, transcription error detection showed lower and more variable performance, with F1 scores ranging from 0.540 to 0.766, indicating that this category remained the most challenging under one-shot prompting.

**TABLE IV:** Model performance by error type (one-shot inference)

| Model | Error Type | Precision | Recall | F1 | 95% CI |
|---|---|---|---|---|---|
| Qwen-3.8-27B |  |  |  |  |  |
|  | Left/right | 0.977 | 0.962 | 0.969 | [0.946, 0.989] |
|  | Interval change | 0.814 | 0.878 | 0.845 | [0.804, 0.901] |
|  | Negation | 0.923 | 0.939 | 0.931 | [0.910, 0.955] |
|  | Transcription | 0.692 | 0.857 | 0.766 | [0.650, 0.877] |
|  | Macro F1 score | ... | ... | 0.878 | ... |
| Gemma-3-27B |  |  |  |  |  |
|  | Left/right | 0.969 | 0.947 | 0.958 | [0.934, 0.981] |
|  | Interval change | 0.820 | 0.911 | 0.863 | [0.820, 0.915] |
|  | Negation | 0.958 | 0.888 | 0.922 | [0.890, 0.947] |
|  | Transcription | 0.846 | 0.524 | 0.647 | [0.462, 0.813] |
|  | Macro F1 score | ... | ... | 0.848 | ... |
| Mistral-3.1-24B |  |  |  |  |  |
|  | Left/right | 0.800 | 0.970 | 0.877 | [0.837, 0.922] |
|  | Interval change | 0.707 | 0.911 | 0.796 | [0.749, 0.847] |
|  | Negation | 0.878 | 0.922 | 0.899 | [0.867, 0.926] |
|  | Transcription | 0.405 | 0.810 | 0.540 | [0.404, 0.639] |
|  | Macro F1 score | ... | ... | 0.778 | ... |
| MedGemma-27B |  |  |  |  |  |
|  | Left/right | 0.976 | 0.939 | 0.958 | [0.925, 0.977] |
|  | Interval change | 0.794 | 0.900 | 0.844 | [0.799, 0.901] |
|  | Negation | 0.952 | 0.894 | 0.922 | [0.891, 0.952] |
|  | Transcription | 0.611 | 0.524 | 0.564 | [0.328, 0.714] |
|  | Macro F1 score | ... | ... | 0.822 | ... |

Table V presents the results of paired bootstrap comparisons under the one-shot prompting strategy. Mistral-3.1-24B significantly outperformed Qwen-3.8-27B in left/right error detection, with an F1 score difference of 0.093 (Holm-adjusted *p* = 0.001). Mistral-3.1-24B also significantly outperformed Gemma-3-27B and MedGemma-27B in left/right error detection, with F1 score differences of 0.081 for both comparisons (Holm-adjusted *p* = 0.001 and *p* = 0.002, respectively). Additionally, Mistral-3.1-24B significantly outperformed Qwen-3.8-27B in transcription error detection, with an F1 score difference of 0.226 (Holm-adjusted *p* = 0.013).

As shown in Table VI, Qwen-3.8-27B achieved the highest overall macro F1 score (0.899) under four-shot inference, followed by Gemma-3-27B (0.887), MedGemma-27B (0.867), and Mistral-3.1-24B (0.795). Across individual error categories, Qwen-3.8-27B achieved the highest F1 scores for left/right (0.966), negation (0.945), and transcription error detection (0.818), whereas Mistral-3.1-24B performed best in interval change error detection (0.882). Despite its strong performance in interval change detection, Mistral-3.1-24B had the lowest F1 scores for the other three error categories, particularly transcription errors (0.485).

**TABLE V:** Paired bootstrap comparisons of model performance under one-shot prompting strategy.

| Error Category | Model Comparison | ΔF1 | 95% CI | *p*-value | Adjusted *p* |
|---|---|---|---|---|---|
| Left/right | Qwen vs. Mistral | 0.093 | [0.057, 0.132] | < 0.001 | 0.001 |
| Left/right | Gemma vs. Mistral | 0.081 | [0.047, 0.119] | < 0.001 | 0.001 |
| Left/right | Medgemma vs. Mistral | 0.081 | [0.042, 0.122] | < 0.001 | 0.002 |
| Transcription | Qwen vs. Mistral | 0.226 | [0.106, 0.356] | 0.001 | 0.013 |

**TABLE VI:** Model performance by error type (four-shot inference)

| Model | Error Type | Precision | Recall | F1 | 95% CI |
|---|---|---|---|---|---|
| Qwen-3.8-27B |  |  |  |  |  |
|  | Left/right | 0.977 | 0.962 | 0.969 | [0.946, 0.989] |
|  | Interval change | 0.814 | 0.878 | 0.845 | [0.804, 0.901] |
|  | Negation | 0.923 | 0.939 | 0.931 | [0.910, 0.955] |
|  | Transcription | 0.692 | 0.857 | 0.766 | [0.650, 0.877] |
|  | Macro F1 score | ... | ... | 0.878 | ... |
| Gemma-3-27B |  |  |  |  |  |
|  | Left/right | 0.969 | 0.947 | 0.958 | [0.934, 0.981] |
|  | Interval change | 0.820 | 0.911 | 0.863 | [0.820, 0.915] |
|  | Negation | 0.958 | 0.888 | 0.922 | [0.890, 0.947] |
|  | Transcription | 0.846 | 0.524 | 0.647 | [0.462, 0.813] |
|  | Macro F1 score | ... | ... | 0.848 | ... |
| Mistral-3.1-24B |  |  |  |  |  |
|  | Left/right | 0.800 | 0.970 | 0.877 | [0.837, 0.922] |
|  | Interval change | 0.707 | 0.911 | 0.796 | [0.749, 0.847] |
|  | Negation | 0.878 | 0.922 | 0.899 | [0.867, 0.926] |
|  | Transcription | 0.405 | 0.810 | 0.540 | [0.404, 0.639] |
|  | Macro F1 score | ... | ... | 0.778 | ... |
| MedGemma-27B |  |  |  |  |  |
|  | Left/right | 0.976 | 0.939 | 0.958 | [0.925, 0.977] |
|  | Interval change | 0.794 | 0.900 | 0.844 | [0.799, 0.901] |
|  | Negation | 0.952 | 0.894 | 0.922 | [0.891, 0.952] |
|  | Transcription | 0.611 | 0.524 | 0.564 | [0.328, 0.714] |
|  | Macro F1 score | ... | ... | 0.822 | ... |

As shown in Table VII, paired bootstrap comparisons identified statistically significant differences between models under four-shot inference. Mistral-3.1-24B performed significantly worse than Qwen-3.8-27B in transcription error detection, with an F1 score difference of 0.333 (Holm-adjusted *p* = 0.001). Mistral-3.1-24B also achieved a significantly lower F1 score than Gemma-3-27B in left/right error detection (F1 score difference = 0.048, Holm-adjusted *p* = 0.047). In contrast, Qwen-3.8-27B and Gemma-3-27B significantly outperformed Mistral-3.1-24B in negation error detection, with F1 score differences of 0.054 (Holm-adjusted *p* = 0.013) and 0.046 (Holm-adjusted *p* = 0.043), respectively.

**TABLE VII:**
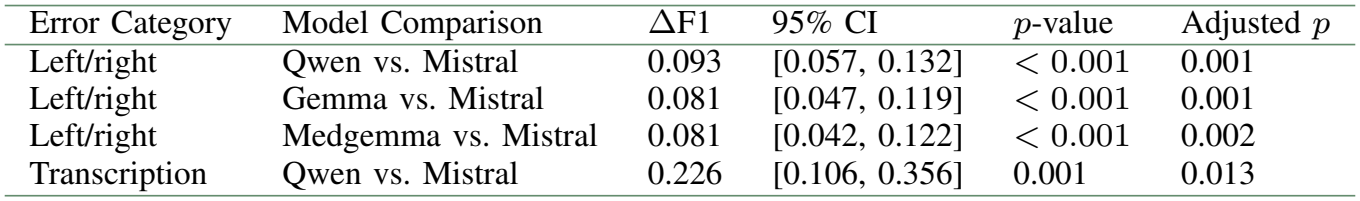
Paired bootstrap comparisons of model performance under four-shot inference.

| Error Category | Model Comparison | ΔF1 | 95% CI | *p*-value | Adjusted *p* |
|---|---|---|---|---|---|
| Left/right | Qwen vs. Mistral | 0.093 | [0.057, 0.132] | < 0.001 | 0.001 |
| Left/right | Gemma vs. Mistral | 0.081 | [0.047, 0.119] | < 0.001 | 0.001 |
| Left/right | Medgemma vs. Mistral | 0.081 | [0.042, 0.122] | < 0.001 | 0.002 |
| Transcription | Qwen vs. Mistral | 0.226 | [0.106, 0.356] | 0.001 | 0.013 |

## IV. Discussion

In this study, we evaluated four fine-tuned generative language models—Qwen-3.8-27B, Gemma-3-27B, Mistral-3.1-24B, and MedGemma-27B—for pathology report error detection. The results demonstrated that these models achieved promising performance in detecting four types of errors: left/right errors, interval change errors, negation errors, and transcription errors. However, performance varied across models, error categories, and prompting strategies. Importantly, no single model consistently achieved the best performance across all evaluation settings, highlighting the need to consider both overall performance and error-specific capabilities when selecting models for clinical applications.

Under zero-shot inference, fine-tuned generative language models achieved high overall macro F1 scores, outperforming the fine-tuned BiomedBERT classification baseline. These findings suggest that fine-tuned generative models can effectively detect multiple categories of pathology report errors without requiring in-context examples during inference.

The analysis of the performance of fine-tuned models under different prompting strategies revealed that in-context prompting did not consistently improve pathology report error detection, and its effects varied by model and error category. Compared with zero-shot inference, both one-shot and four-shot prompting generally reduced macro F1 scores, although four-shot prompting partially recovered performance for several models. This decline may be partly attributable to the random selection of in-context examples, as the relevance and representativeness of these examples may influence model performance. Carefully selecting examples for few-shot prompts may therefore help improve error detection performance. However, previous studies on radiology report error detection found that the effectiveness of few-shot prompting varied across error categories and depended on the relevance of the selected examples.^23^ Furthermore, few-shot performance can be sensitive to prompt format, example selection, and example order.^33^ These findings highlight the importance of example selection and the need to evaluate prompting strategies across different types of pathology report errors.

Performance differed across error categories, suggesting that pathology report error detection presents distinct challenges depending on the nature of the discrepancy. Errors involving left/right laterality, interval changes, and negation require models to recognize clinically meaningful differences in contextual information, whereas transcription errors may involve a broader range of lexical, grammatical, and semantic inconsistencies. The comparatively variable performance observed for transcription errors indicates that detecting these errors may be particularly challenging for some models.

Several limitations should be considered when interpreting these findings. First, the evaluation dataset was relatively limited in size and included both real-world pathology reports and synthetically generated report-error pairs, which may not fully represent the diversity and complexity of errors encountered in routine clinical practice. Second, the study focused on four predefined error categories, leaving other clinically relevant discrepancies unexplored. Third, only a limited number of generative language models and prompting configurations were evaluated, and the observed variation in performance highlights the potential influence of model selection and in-context examples. Fourth, although classification metrics and paired bootstrap analyses provided insights into model performance and statistical uncertainty, they do not fully capture the clinical consequences of missed errors and false-positive alerts. Finally, high classification performance does not establish clinical readiness. Future studies should validate these findings using larger, independent datasets containing naturally occurring pathology report errors across multiple institutions and subspecialties, explore broader error categories and prompting strategies, and evaluate the clinical utility of these models in prospective workflows involving practicing pathologists.

In summary, this study demonstrates the potential of fine-tuned generative language models for automated pathology report error detection across four clinically relevant error categories. Model performance varied by error type and prompting strategy, and paired bootstrap analyses identified statistically significant differences in selected model comparisons. Qwen-3.8-27B and Mistral-3.1-24B demonstrated strong overall performance under different evaluation settings, while the results also highlighted specific weaknesses, particularly in transcription error detection for some model configurations. These findings underscore the importance of evaluating models at both the aggregate and error-category levels rather than assuming that a single model or prompting strategy is universally optimal. Further validation using larger, real-world datasets and prospective clinical evaluation is needed to establish the reliability and practical utility of these approaches in pathology report quality assurance.

## Data Availability

All data produced in the present study are available upon reasonable request to the authors

